# Club-like epithelial enrichment of a ferro-aging gene signature in prostate adenocarcinoma, with FRG-relative prognostic gain comparable to senescence

**DOI:** 10.64898/2026.12.17.26370636

**Authors:** Qiutao Gu, Anqi Yang, Jiawei Pan, Yangyang Sun, Jundong Zhu, Jie Shen, Jian Shi, Min Fan

**Affiliations:** The First People’s Hospital of Changzhou (The Third Affiliated Hospital of Soochow University), Changzhou, Jiangsu, China

**Author notes:** These authors contributed equally: Qiutao Gu, Anqi Yang, Jiawei Pan. Co-corresponding authors: Jian Shi and Min Fan. Correspondence should be addressed to J.S. or M.F.

## Abstract

Ferroptosis–aging (“ferro-aging”) gene programs have been proposed as shared transcriptional states across tissues. Their cell-type context and prognostic incremental value in prostate adenocarcinoma remain unclear. We scored public prostate single-cell RNA-seq and TCGA-PRAD bulk transcriptomes using a frozen 95-gene ferro-aging signature (GS-FA). Ferroptosis-regulator (FRG) and senescence (SEN) sets served as locked comparators. GS-FA was enriched in club-like epithelium at the donor level (paired Wilcoxon p=0.0039; 11/11 donors concordant). An independent scorer reproduced the enrichment (UCell p=0.0087). The enrichment was replicated in two independent single-cell cohorts (random-effects pooled Hedges g=1.11, 39 donors, p=0.006). The FRG comparator showed no club enrichment (p=0.230), whereas the senescence set did (p=0.0039). Ferro-aging is thus a composite, senescence-overlapping state. A predeclared AR-low main effect was not supported (p=0.094), although club enrichment persisted within AR-low cells (p=0.0017). Both prespecified GS-FA–intersect genes, LCN2 and SETD7, replicated at the gene level in both replication cohorts (all four tests p≤0.002, directions concordant). In TCGA-PRAD progression-free interval (n=460, 90 events), an elastic-net Cox FA risk score outperformed FRG (cross-validated C-index 0.709 vs 0.632). It was comparable to SEN (0.696). FA retained a unique increment beyond clinical+SEN (out-of-fold ΔC=+0.029, bootstrap 95% CI 0.001–0.060). Locked external transfer supported directionality in two cohorts. Two stress tests quantify the robustness of these claims. A six-gene hub classifier did not survive leak-free nested evaluation (median out-of-fold AUROC 0.580 vs 0.712 under leaky selection). Post-hoc evidence across six upgrade paths for LCN2 was uniformly negative, leaving LCN2 an expression-level candidate for experimental validation. These results establish club-like epithelium as the cellular site of ferro-aging program activity in prostate adenocarcinoma. They also deliver a senescence-overlapping prognostic score with FRG-relative gain.

## Introduction

Prostate adenocarcinoma remains a leading cause of male cancer mortality, and bulk prognostic signatures often blend cell-state programs that are difficult to interpret without single-cell context. Ferroptosis, an iron- and lipid-peroxidation–dependent form of regulated cell death^1^, and cellular senescence are frequently co-mentioned in aging and cancer transcriptomes. The composite “ferro-aging” concept, introduced in primates with a 95-gene signature^2^, aims to capture that overlap. An open version of the gene table has begun to be reused as a de facto standard across disease templates, including kidney disease^3^ and renal cell carcinoma^4^. Treating ferro-aging as an independent, irreplaceable prognostic axis, however, requires explicit ablation against ferroptosis-regulator and senescence libraries. Recent reassessments have shown that it also requires inference at the level of donors rather than cells^5,6^.

Prior pure-bioinformatics work in chronic kidney disease illustrated a full discovery-to-knockout computational arc for ferro-aging programs, including multi-algorithm hub nomination and in silico perturbation^3^. Whether an analogous spine is informative in prostate cancer, and where it fails, is an open, disease-specific question. Club-like epithelial cells in the prostate have emerged as a transcriptionally distinct epithelial state^7^; whether ferro-aging scores concentrate there is testable in public scRNA-seq resources such as GSE141445^8^. In benign prostatic hyperplasia, the same organ’s ferro-aging template reported cell-level associations that were not reproduced at donor level^5^. A donor-level design is therefore the minimum evidentiary requirement for any prostate ferro-aging claim.

Here we evaluate a frozen GS-FA signature (n=95; Table 1) in prostate adenocarcinoma under a prespecified analysis plan (Figure 1). All primary single-cell tests are performed at the level of donors, not cells. FA is compared with FRG and SEN under locked elastic-net Cox models on a common analysis set. AR-low enrichment is treated as a falsifiable arm. Hub nomination is evaluated with nested cross-validation, so that feature selection never sees held-out data. External cohorts are scored with locked coefficients. scTenifoldKnk is run alongside random-gene null knockouts. Discovery, clinical and external cohorts are summarized in Table 4. The goal is a computational story spanning localization, ablation, external transfer, and a gene-level hypothesis.

**Figure 1.**
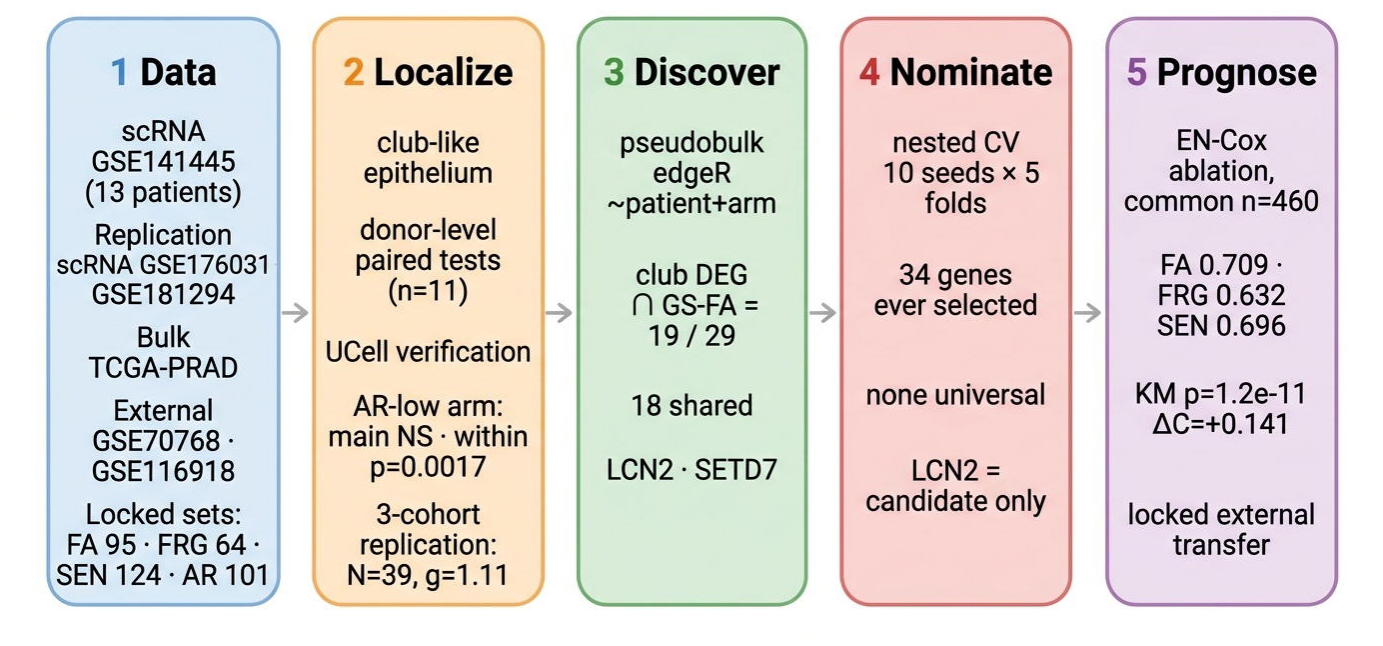
Study design. Five-column schematic: discovery, replication and external cohorts with locked gene sets; donor-level single-cell localization with UCell verification and three-cohort replication; club-linked pseudobulk discovery; hub nomination under nested cross-validation; EN-Cox prognosis with dual external cohorts.

**Table 1.** Locked gene sets. GS-FA (n=95), GS-FRG (n=64), GS-SEN (n=124) and GS-AR with gene counts, provenance and freeze status.

## Results

### Study design and locked gene sets

The analysis covered four claim layers: localization, discovery, hub nomination and prognosis (Figure 1). GS-FA (n=95), GS-FRG (n=64), GS-SEN (n=124) and GS-AR (androgen response; n=101) were frozen with provenance hashes before scoring (Table 1). Primary cohorts were GSE141445 for single-cell localization, TCGA-PRAD for bulk ablation, and GSE70768 plus GSE116918 for external transfer (Table 4). All headline analyses were derived end-to-end under a single frozen seed (20261126) with script-hash auditing; the full audit trail is available in the accompanying repository.

### GS-FA concentrates in club-like epithelium at the donor level and is distinguishable from FRG

We scored GS-FA, FRG, SEN and AR gene sets on GSE141445 prostate scRNA-seq (13 patients; 25,574 epithelial cells, of which 296 club-like; one patient contributed a lymph-node metastasis). Because cells from the same donor are not independent observations, all inferential tests use donors as the unit of analysis. Per-donor median scores were computed for club-like versus other epithelial cells in the 11 donors meeting the eligibility floor (≥5 club and ≥5 other epithelial cells). Scores were compared by paired Wilcoxon tests. FA was higher in club-like than other epithelium in 11/11 donors (median 0.166 vs 0.103; paired Wilcoxon p=0.0039, asymptotic; exact p=9.8e-4; Figure 2A; Table 2). An independent re-scoring of the same cells with UCell reproduced the enrichment (Spearman ρ=0.887 between primary and UCell donor medians; paired p=0.0087; Figure 2B). A linear mixed model with a donor random intercept on all eligible cells was concordant (club coefficient +0.062, likelihood-ratio p<2.2e-16).

**Figure 2.**
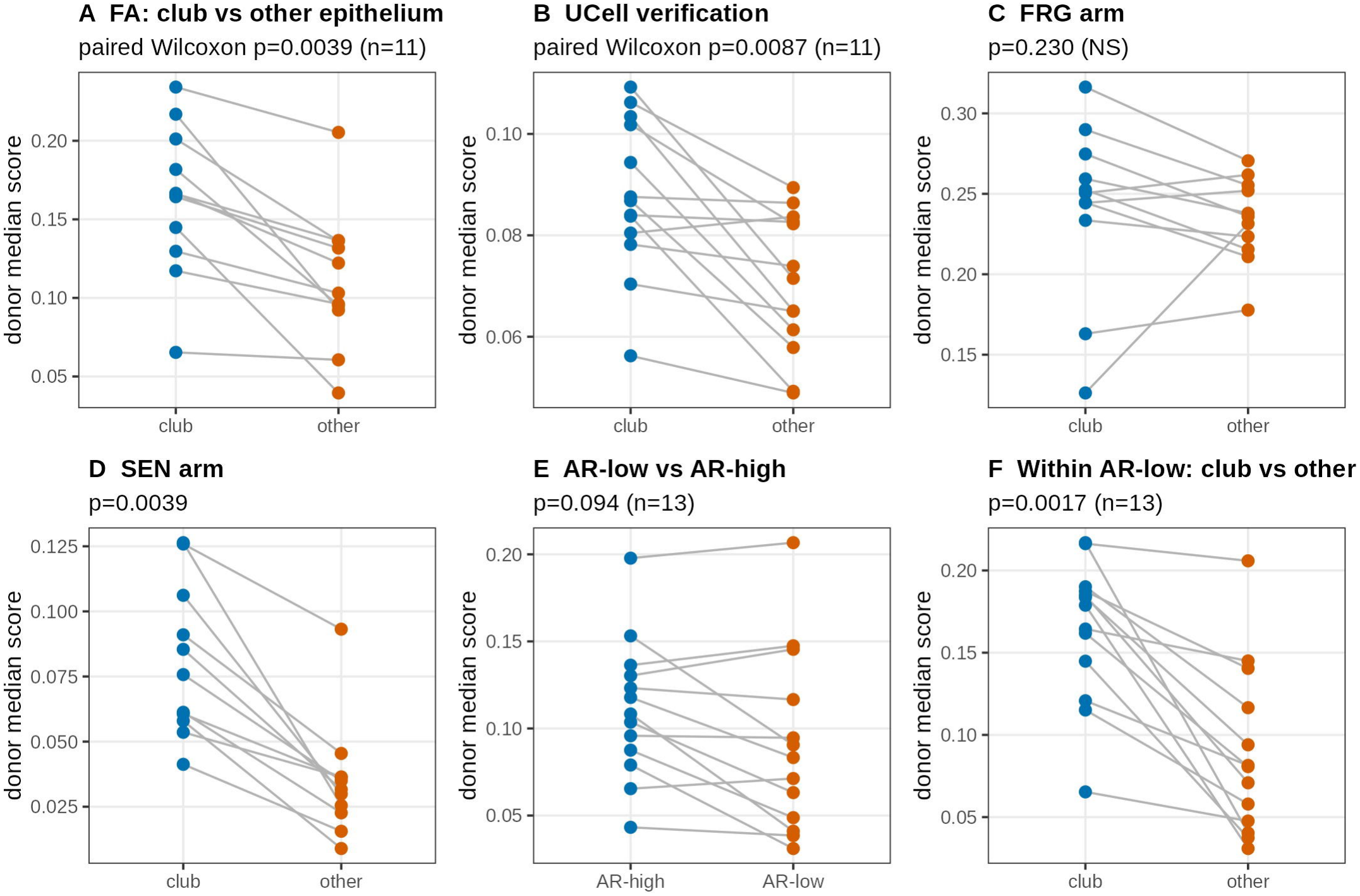
Donor-level single-cell localization of GS-FA. **(A)** Per-donor median FA score in club-like versus other epithelial cells (n=11 eligible donors; paired Wilcoxon p=0.0039; medians 0.166 vs 0.103; 11/11 donors concordant). **(B)** Independent UCell re-scoring, same contrast (p=0.0087; Spearman ρ=0.887 with primary scores). **(C)** FRG comparator arm (p=0.230, NS). **(D)** SEN comparator arm (p=0.0039). **(E)** Predeclared AR-low main effect (AR-low vs AR-high, n=13; p=0.094, NS). **(F)** Club versus other epithelium within AR-low cells (n=13; p=0.0017). Lines connect paired donors; all tests donor-level.

**Table 2.** Single-cell localization statistics (donor-level). Paired Wilcoxon tests on per-donor medians, club-like vs other epithelium: FA p=0.0039 (n=11; exact 9.8e-4; medians 0.166 vs 0.103); UCell verification p=0.0087 (ρ=0.887); FRG p=0.230 (NS); SEN p=0.0039; AR-low main effect p=0.094 (n=13); within-AR-low club vs other p=0.0017 (n=13; ≥5-cell sensitivity n=10, p=0.0059); LMM sensitivity club coefficient +0.062 (LRT p<2.2e-16). **Replication block:** GSE176031 (Song 2022, native club annotation; 10/11 donors eligible; 9/10 concordant; exact Wilcoxon p=0.0098; Hedges g=1.22, 95% CI 0.42–2.01) and GSE181294 (Hirz 2023, native Epithelial_Club; 18/18 eligible; 16/18 concordant; exact p=5.3e-4; g=0.99, 0.43–1.54); three-cohort DerSimonian–Laird random-effects pooled g=1.11 (Hartung–Knapp–Sidik–Jonkman 95% CI 0.74–1.48, p=0.006; I2=0%, Cochran’s Q p=0.83; leave-one-out pooled estimates 1.06/1.07/1.23, all positive). **Gene-level replication** (donor-level pseudobulk CPM, same eligibility floor): LCN2 higher in club in 10/10 GSE176031 donors (median CPM 622 vs 17; p=0.0020; g=2.68) and 16/18 GSE181294 donors (785 vs 98; p=3.8e-4; g=1.32); SETD7 lower in 10/10 (97 vs 200; p=0.0020; g=−1.22) and 14/18 (33 vs 69; p=5.3e-4; g=−0.71); all four tests pass Bonferroni α=0.0125.

The comparator arms sharpened the interpretation. The ferroptosis-regulator comparator showed no club enrichment (paired p=0.230; Figure 2C), so the FA signal is not a relabelled ferroptosis-regulator effect. The senescence set was likewise enriched (p=0.0039; Figure 2D), consistent with ferro-aging as a composite state overlapping senescence. A predeclared test that FA would be elevated in AR-low cells was not supported as a main effect. AR-low cells scored, if anything, lower (median 0.083 vs 0.108 in AR-high; p=0.094, n=13 donors; Figure 2E). Within AR-low cells, however, the club-versus-other enrichment persisted (median 0.179 vs 0.081; p=0.0017, n=13; ≥5-cell sensitivity n=10, p=0.0059; Figure 2F; Table 2). Androgen-response stratification therefore does not overturn the club localization.

The club enrichment replicated in two independent prostate scRNA-seq cohorts under the locked protocol (Figure S4; Table 2). GS-FA was re-scored with the identical scoring function on tumor-arm cells of GSE176031 (Seq-Well S3; club labels from the authors’ native epithelial annotation)⁹ and GSE181294 (10x Chromium; native Epithelial_Club label)^10^. No replication label is therefore derived from GS-FA itself. Under the same eligibility floor, 10/11 and 18/18 donors were eligible. Club cells scored higher than other epithelium in 9/10 GSE176031 donors (paired Wilcoxon exact p=0.0098) and 16/18 GSE181294 donors (exact p=5.3e-4). A DerSimonian–Laird random-effects meta-analysis of per-cohort standardized effects (Hedges g of the donor-level club−other median difference) across the three cohorts (39 donors) gave a pooled g=1.11 (Hartung–Knapp–Sidik–Jonkman 95% CI 0.74–1.48; p=0.006). Between-cohort heterogeneity was not detectable (I2=0%; Cochran’s Q p=0.83). All three leave-one-out pooled estimates remained positive (1.06–1.23; two-cohort intervals are intrinsically wide). Gene-level replication followed for the two predeclared intersect genes, using donor-level pseudobulk expression (counts summed within donor and arm, CPM-normalized; paired log2(CPM+1) differences; same eligibility floor). LCN2 was higher in club than other epithelium in 10/10 GSE176031 donors (median CPM 622 vs 17; exact p=0.0020; g=2.68, 95% CI 1.32–4.04). The same direction held in 16/18 GSE181294 donors (785 vs 98; p=3.8e-4; g=1.32, 0.70–1.95). SETD7 was lower in 10/10 (97 vs 200; p=0.0020; g=−1.22, −2.01–−0.42) and 14/18 (33 vs 69; p=5.3e-4; g=−0.71, −1.22–−0.21), respectively. Both directions matched the discovery pseudobulk, and all four tests passed the Bonferroni threshold (α=0.0125) for the two predeclared genes. Club-epithelial enrichment of GS-FA is therefore a cross-cohort, cross-platform property of prostate tumor tissue rather than a discovery-cohort artifact.

### Club pseudobulk DEG ∩ GS-FA yields a donor-level discovery layer

Club-like versus other epithelial differential expression was computed as donor-level pseudobulk (edgeR quasi-likelihood, design ∼patient+arm), which keeps the donor as the unit of inference. This is a localization-linked contrast, not a disease–control design. Intersecting FDR<0.05 hits with GS-FA gave 19 genes in the primary ≥10-cells-per-donor arm (7 donors) and 29 genes in a ≥5-cell sensitivity arm (11 donors). A total of 18 genes was shared between arms (Figure 3A–B). LCN2 (log2FC=+3.42, FDR=1.2e-3) and SETD7 (log2FC=−1.70, FDR=1.5e-3) were significant in both arms; SOCS2 reached significance only in the ≥5-cell arm. Donor-level mean expression of representative intersect genes (LCN2, CD74, HMOX1, SETD7, BAP1, TFRC) is shown in Figure 3C.

**Figure 3.**
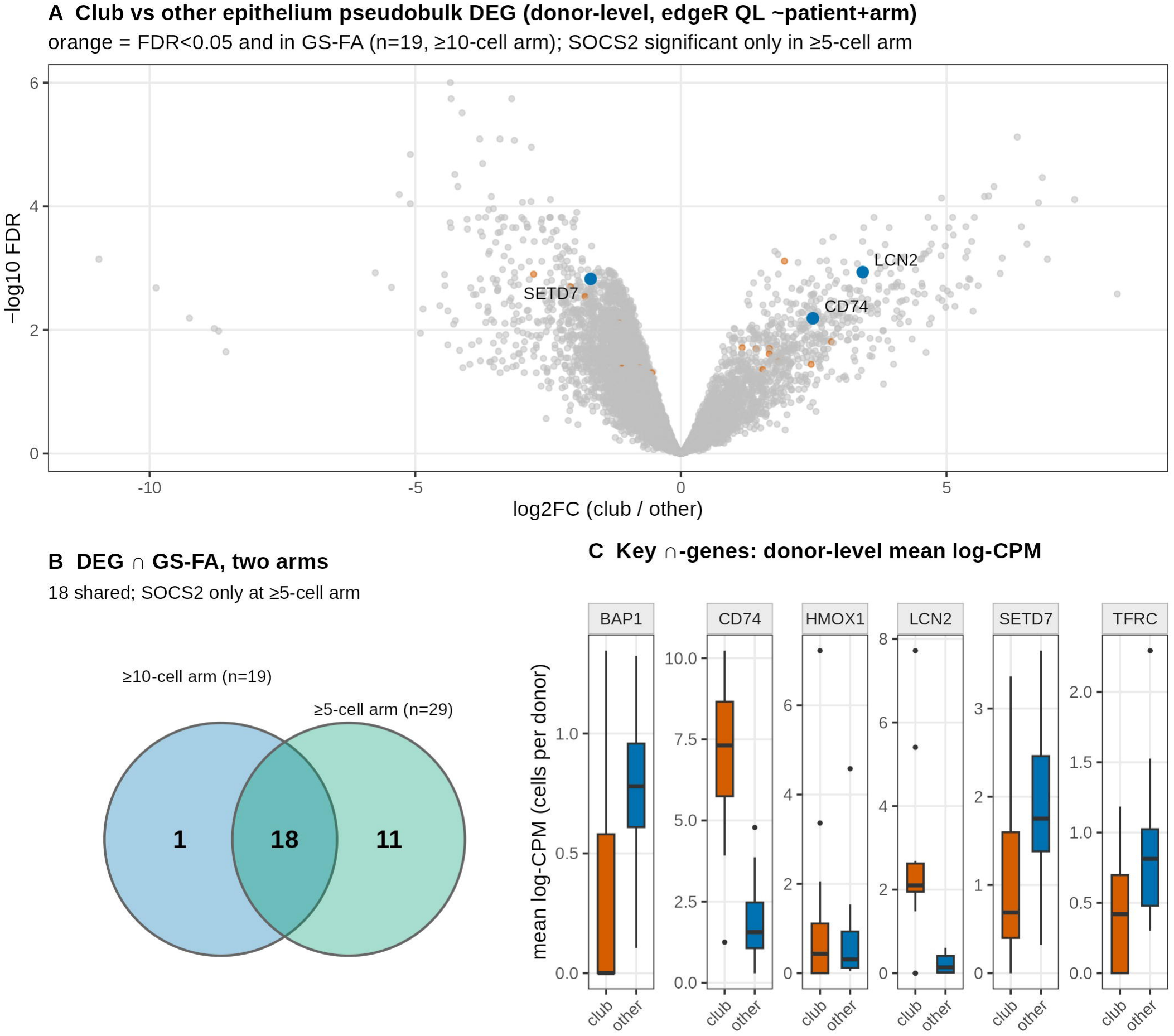
Donor-level club-linked discovery within GS-FA. Localization contrast (club-like versus other epithelium), pseudobulk edgeR QL ∼patient+arm. **(A)** Volcano of the ≥10-cell arm; orange = FDR<0.05 ∩ GS-FA (n=19); LCN2/SETD7/CD74 labelled in blue (HMOX1 FDR=0.087, not significant in this arm); SOCS2 significant only in the ≥5-cell arm. **(B)** Venn of GS-FA intersects at the two arms (19 vs 29; 18 shared). **(C)** Donor-level mean log-CPM of representative intersect genes (LCN2, CD74, HMOX1, SETD7, BAP1, TFRC).

### Bulk EN-Cox ablation on a common analysis set: FA exceeds FRG and is comparable to SEN

On TCGA-PRAD, 493 patients had progression-free interval (PFI) annotation and 93 events. Models were compared on the common complete-case analysis set across the three gene sets (n=460; 90 events; Tables 4–5), so that no contrast is confounded by differing sample sizes. Locked elastic-net Cox models (EN-Cox; glmnet, α=0.5) gave five-fold CV C-indices of 0.709 (FA), 0.632 (FRG) and 0.696 (SEN) (Figure 5A; Table 3; ΔFA−FRG=+0.077; ΔFA−SEN=+0.013). An independent engine (lifelines) refit on identical folds reproduced the ordering (0.696/0.667/0.690; Figure 5A).

**Table 3.** TCGA EN-Cox ablation (common analysis set). Five-fold CV C-index on n=460 (90 events): glmnet FA 0.709 / FRG 0.632 / SEN 0.696; lifelines bridge on identical folds 0.696 / 0.667 / 0.690. ΔFA−FRG=+0.077; ΔFA−SEN=+0.013.

Median-split FA EN-Cox risk stratified PFI (log-rank p=1.2e-11; Figure 5B; Table 5); time-dependent AUROC was 0.799, 0.794 and 0.773 at 12, 36 and 60 months (Figure 5C). On the clinical complete-case subset (n=453; 89 events), FA risk was associated with PFI in univariable analysis (HR=2.53 per SD of the risk score, 95% CI 2.07–3.10, p=3.3e-19). FA risk remained independently associated after adjustment for age and pathologic T (multivariable HR=2.38 per SD, 95% CI 1.91–2.95, p=5.0e-15; Table 5). Adding FA risk to the clinical covariates improved the C-index from 0.618 to 0.759 (ΔC=+0.141; Figure 5D). On the same subset, the comparator signatures gave similar increments over clinical covariates (clinical+FRG C=0.747, ΔC=+0.128; clinical+SEN C=0.755, ΔC=+0.137). In a joint model (clinical+SEN+FA C=0.773), FA retained a small but significant unique contribution beyond clinical+SEN (ΔC=+0.018; likelihood-ratio p=4.0e-4). SEN likewise added modestly beyond clinical+FA (ΔC=+0.014; p=0.017), so the ferroptosis-flavored component of FA is not redundant with senescence (Table 5). In-sample increments are optimistic, so the head-to-head was re-derived with each signature’s five-fold out-of-fold risk score held fixed and only the combining Cox coefficients refit. Under this out-of-fold evaluation, C was 0.618 (clinical), 0.702 (clinical+FA), 0.649 (clinical+FRG), 0.685 (clinical+SEN) and 0.714 (clinical+SEN+FA). The FA unique increment beyond clinical+SEN persisted (ΔC=+0.029; patient-level bootstrap 95% CI 0.001–0.060), whereas the SEN unique increment beyond clinical+FA did not (ΔC=+0.011; 95% CI −0.003–0.041) (Table 5). Post-hoc validation of the FA model on cross-validation out-of-fold predictions supported its 36-month risk estimates. Calibration across quintiles of predicted risk tracked Kaplan–Meier-observed event rates (predicted/observed 0.073/0.037, 0.123/0.151, 0.175/0.186, 0.248/0.272, 0.402/0.372). Decision-curve analysis11 showed higher net benefit for clinical covariates plus FA risk than for clinical covariates alone across threshold probabilities of roughly 15–50% (Supplementary Figure S3).

### Dual external transfer with locked coefficients

On GSE70768 biochemical recurrence (BCR) case–control labels (n=112; 19 BCR events; Table 4), locked FA risk (TCGA coefficients applied without retraining) gave AUROC 0.701 (92/95 signature genes covered). FRG and SEN gave 0.608 and 0.732, respectively (Figure 5E). On GSE116918 BCR survival (n=248; 56 events; 91/95 FA coverage), locked FA risk gave C=0.592, exceeding FRG (0.585) and SEN (0.558) (Figure 5E). External transfer therefore supports directionality of the FA signature, with the FA–SEN ordering differing between cohorts (SEN higher on GSE70768, FA higher on GSE116918).

**Table 4.** Cohort overview. GSE141445 (13 patients; 25,574 epithelial cells; 296 club-like; 11 eligible donors ≥5 club & ≥5 other epithelial cells), TCGA-PRAD (493 with PFI annotation, 93 events; common analysis set n=460, 90 events), GSE70768 (n=112; 19 BCR), GSE116918 (n=248; 56 events; FA coverage 91/95). Roles, sizes and endpoints.

**Table 5.** TCGA clinical summary. KM log-rank p=1.2e-11 (median-split FA risk, PFI); Cox models on the clinical complete-case subset (n=453; 89 events): FA risk univariable HR=2.53 per SD (95% CI 2.07–3.10, p=3.3e-19), multivariable HR=2.38 per SD (95% CI 1.91–2.95, p=5.0e-15) with age (HR=1.005/yr, p=0.74) and pathologic T (HR=1.45/stage, p=0.12) not significant; C-index: clinical 0.618 → +FA risk 0.759 (ΔC=+0.141); comparator increments on the same subset: clinical+FRG 0.747 (ΔC=+0.128), clinical+SEN 0.755 (ΔC=+0.137); joint clinical+SEN+FA 0.773 with FA unique increment ΔC=+0.018 over clinical+SEN (likelihood-ratio p=4.0e-4) and SEN unique increment ΔC=+0.014 over clinical+FA (p=0.017); out-of-fold score version (fixed five-fold OOF risk scores, combining coefficients refit on n=453): clinical 0.618, +FA 0.702, +FRG 0.649, +SEN 0.685, joint 0.714, FA unique increment beyond clinical+SEN ΔC=+0.029 (bootstrap 95% CI 0.001–0.060; 2,000 replicates), SEN beyond clinical+FA ΔC=+0.011 (−0.003–0.041); time-dependent AUROC 0.799/0.794/0.773 at 12/36/60 months.

In GSE116918 (n=248, 56 BCR events), the locked FA risk score remained prognostic after adjustment for Gleason grade, T stage and age (HR per SD 1.38, p=0.0036; C-index 0.615 to 0.650, delta +0.036; 91/95 signature genes covered). An unweighted mean-z summary of the same genes carried no signal in either cohort (TCGA-PRAD p=0.93; GSE116918 p=0.99), indicating that the prognostic content of GS-FA resides in the trained gene weights rather than the signature’s average expression; we report both forms.

### Hub nomination re-evaluated: selection instability and a leak-free benchmark

A six-gene machine-learning panel (“Hub6”: BAP1, HMOX1, LCN2, TFRC, TLR4, WWTR1) was nominated by LASSO/SVM-RFE/random-forest consensus. The panel reached an out-of-fold AUROC of 0.712 when genes were selected on the full dataset before cross-validation, an evaluation that leaks. Under nested cross-validation (10 seeds × 5 folds) with the entire selection procedure re-run inside each training fold, no gene was selected in all 50 folds. Across folds, 34 genes passed selection at least once, led by MAPK1 (15/50), MEN1 (14/50), BAP1 (13/50) and TFRC (10/50), with LCN2 selected in 8/50 (Figure 4A; Table 6). The nested out-of-fold AUROC had a median of 0.580 (range 0.475–0.622; Figure 4B; Table 7). A conditional evaluation of the fixed Hub6 (selection on full data, then cross-validation) recovers AUROC=0.710 (Figure 4B, dashed line), confirming that the 0.712 performance was a selection-leak artifact. Locked external transfer of the fixed Hub6 gave AUROC=0.765 on GSE70768 but C=0.533 on GSE116918, below all three gene-set signatures. The high GSE70768 value is best read as endpoint shift (PFI→binary BCR) plus a small event count (19 BCR), not as evidence of a transportable classifier. Under the predeclared composite rule (club enrichment ∩ EN-Cox coefficient), LCN2 remains the nominated gene. Given fold-level instability for every candidate, we report LCN2 strictly as a candidate for experimental validation, not as a validated hub.

**Figure 4.**
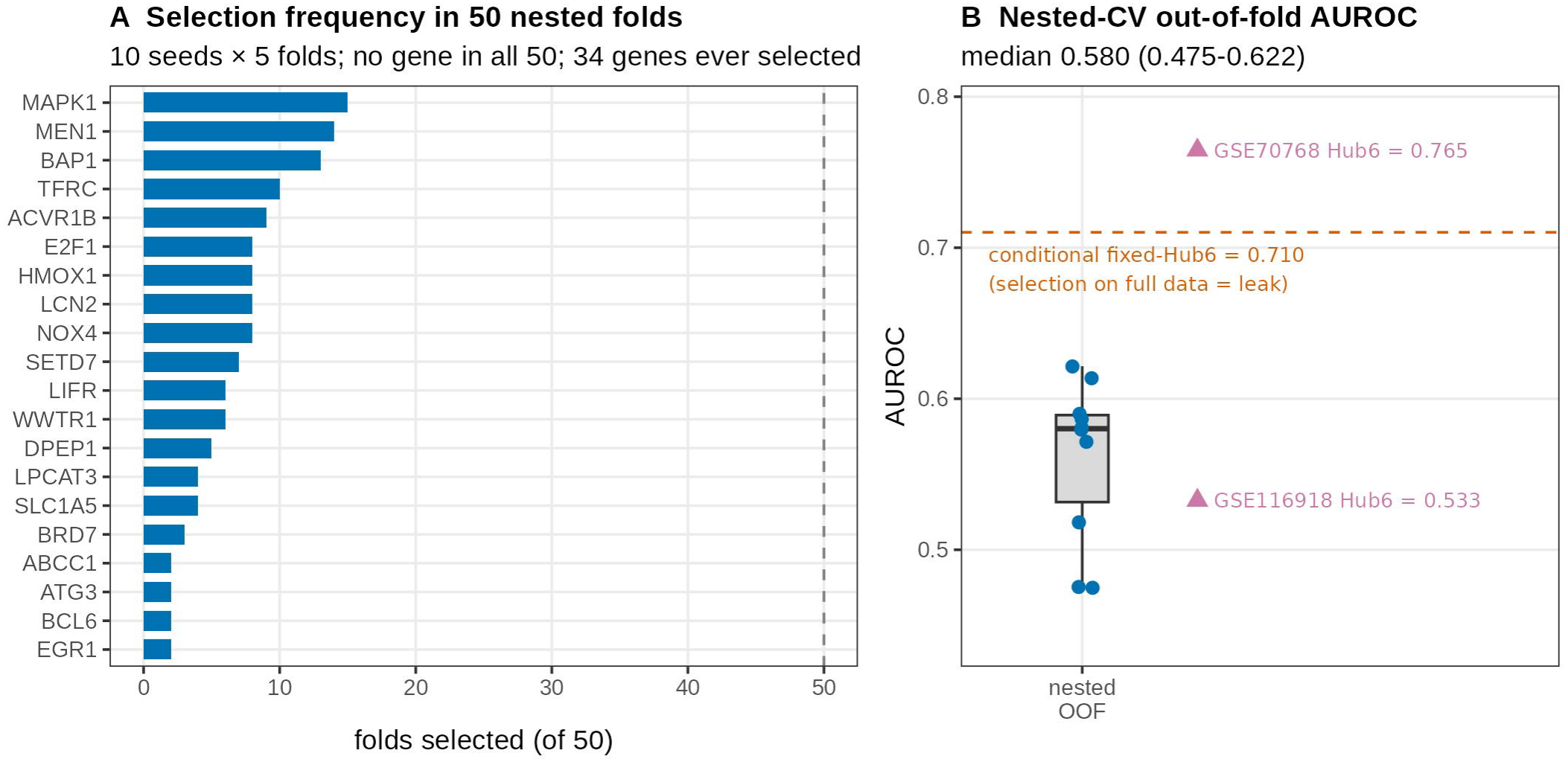
Hub nomination under leak-free evaluation. **(A)** Per-gene selection counts across 50 nested folds (10 seeds × 5 outer folds), top 20 shown; dashed line marks selection in all 50 folds, achieved by no gene; 34 genes were ever selected. **(B)** Nested out-of-fold AUROC across the 10 seeds (median 0.580, range 0.475–0.622); dashed orange line marks the conditional fixed-Hub6 evaluation (0.710), which selects on full data and is shown as a leak reference, not a result; triangles mark locked external Hub6 transfer (GSE70768 AUROC=0.765; GSE116918 C=0.533), illustrating that external performance above the nested internal estimate is a red flag, not evidence of transportability.

**Figure 5.**
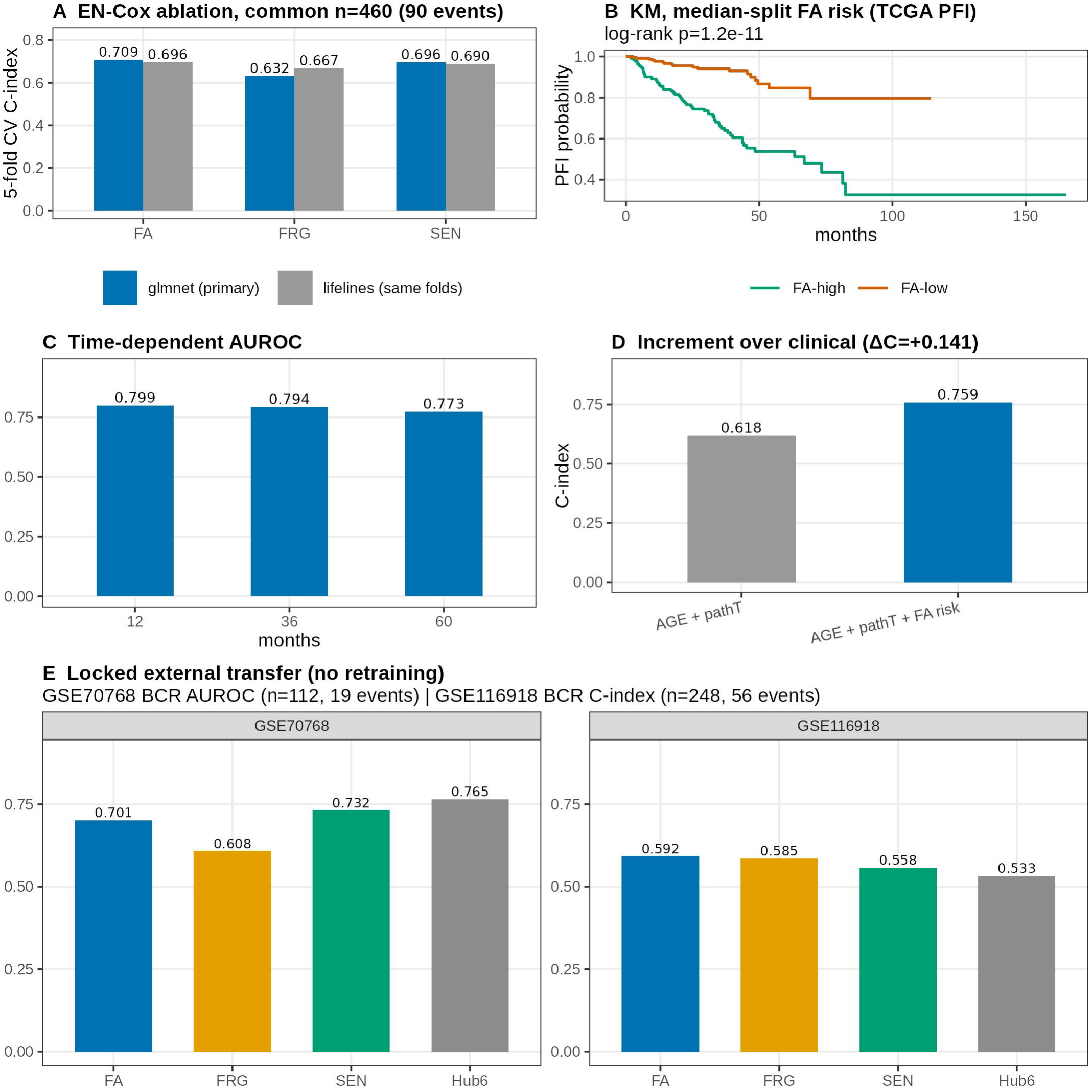
Prognosis and locked external transfer. **(A)** Five-fold CV C-index for EN-Cox models on the common analysis set (n=460; 90 events): glmnet FA 0.709, FRG 0.632, SEN 0.696; lifelines bridge on identical folds 0.696/0.667/0.690. **(B)** Kaplan–Meier curves for median-split FA EN-Cox risk on TCGA PFI (log-rank p=1.2e-11). **(C)** Time-dependent AUROC at 12/36/60 months (0.799/0.794/0.773). **(D)** C-index for clinical covariates (age + pathologic T) without and with FA risk (0.618 → 0.759; ΔC=+0.141); comparator increments on the same subset: FRG +0.128, SEN +0.137; joint clinical+SEN+FA 0.773, with FA unique increment +0.018 over clinical+SEN (likelihood-ratio p=4.0e-4). Out-of-fold score version (fixed five-fold OOF risk scores, combining coefficients refit): clinical 0.618, +FA 0.702, +FRG 0.649, +SEN 0.685, joint 0.714; FA unique increment beyond clinical+SEN ΔC=+0.029 (bootstrap 95% CI 0.001–0.060), SEN beyond clinical+FA ΔC=+0.011 (−0.003–0.041). **(E)** Locked external transfer (no retraining): GSE70768 BCR AUROC FA 0.701, FRG 0.608, SEN 0.732, Hub6 0.765 (n=112; 19 BCR); GSE116918 BCR C-index FA 0.592, FRG 0.585, SEN 0.558, Hub6 0.533 (n=248; 56 events).

**Table 6.** Hub nomination top candidates (with instability caveat). Composite predeclared rule (club enrichment ∩ EN-Cox coefficient) nominates LCN2; note that fold-level selection is unstable for every gene (34 genes ever selected across 50 nested folds; none universal; LCN2 8/50). Interpret as prioritization for experimental validation only.

**Table 7.** Hub6 classifier metrics under leak-free evaluation. Nested-CV (10 seeds × 5 folds, selection inside folds) OOF AUROC: median 0.580, range 0.475–0.622. Conditional fixed-Hub6 evaluation (selection on full data) = 0.710, reported solely as a leak reference. Locked external transfer of fixed Hub6: GSE70768 AUROC=0.765 (n=112; 19 BCR), GSE116918 C=0.533.

### scTenifoldKnk in silico knockout of LCN2 is non-informative against null controls

scTenifoldKnk virtual knockout of LCN2 on the epithelial count matrix (1,693 genes tested) yielded 17 genes at FDR<0.05, of which 15 were ribosomal. Three random-gene null knockouts (EIF4EBP1, EXOSC8, LTBP1) yielded 7, 20 and 20 FDR<0.05 genes, likewise ribosome-dominated. LCN2 knockout is therefore indistinguishable from null perturbations in this dataset.

### Post-hoc external evidence: six conceivable upgrade paths for LCN2, all negative

Finally, we asked whether any freely available external evidence could upgrade LCN2 beyond an expression-level candidate; all six post-hoc paths were negative (five are shown in Figure 6; the Mendelian-randomization test is reported in text). First, cellular essentiality: across 1,150 DepMap 24Q2 cell lines^12^, LCN2 was non-essential in every lineage. In nine prostate adenocarcinoma lines, Chronos scores spanned −0.315 (PC-3) to −0.018 (WPE1-NA22; median −0.144), and none reached the −0.5 dependency threshold. The TFRC control reached −1.27/−1.30/−1.54 in PC-3/22Rv1/LNCaP, an expected null for a secreted protein. Second, human genetics: GTEx v8^13^ lists no significant LCN2 cis-eQTL in prostate tissue (n≈245 donors), versus seven in whole blood. Open Targets^14^ reports no genetic association with prostate cancer (overall score 0.091, derived entirely from text mining). At the protein level this question is now directly answerable: a strong cis-pQTL instrument for circulating LCN2 exists in UKB-PPP^15^ (lead variant 9:128147523, F-statistic≈82, n=32,530). Single-instrument cis-MR against the PRACTICAL prostate-cancer GWAS^16^ (79,148 cases, 61,106 controls) gives Wald-ratio OR 1.12 per normalized LCN2 unit (95% CI 0.18–6.8; p=0.91), and no genome-wide-significant prostate-cancer signal exists at the LCN2 locus (window minimum p=8.8e-8). Circulating LCN2 is therefore not a detectable causal risk factor for prostate cancer at population scale; tumor-local paracrine LCN2 remains outside the reach of plasma instruments. Third, paracrine signaling: formal communication inference (CellChat^17^ on GSE141445; 605 significant ligand–receptor interactions across 54 pathways) assigned zero communication probability to the LCN2–SLC22A17/LRP2 axis in all 81 source→target compartment pairs (p=1.0). This null held even after both pairs were manually added to the ligand–receptor database (both are absent from the default CellChatDB). The club-like→stroma expression pattern is therefore an expression-level hint only. Together with the unstable panel nomination (Figure 4) and the non-informative virtual knockout, all six conceivable upgrade paths (marker panel, cellular essentiality, human genetics, protein-level Mendelian randomization, paracrine signaling and in silico perturbation) are negative. LCN2 thus remains strictly a candidate for experimental validation, and the gene-level arc of this study is closed rather than unresolved.

**Figure 6.**
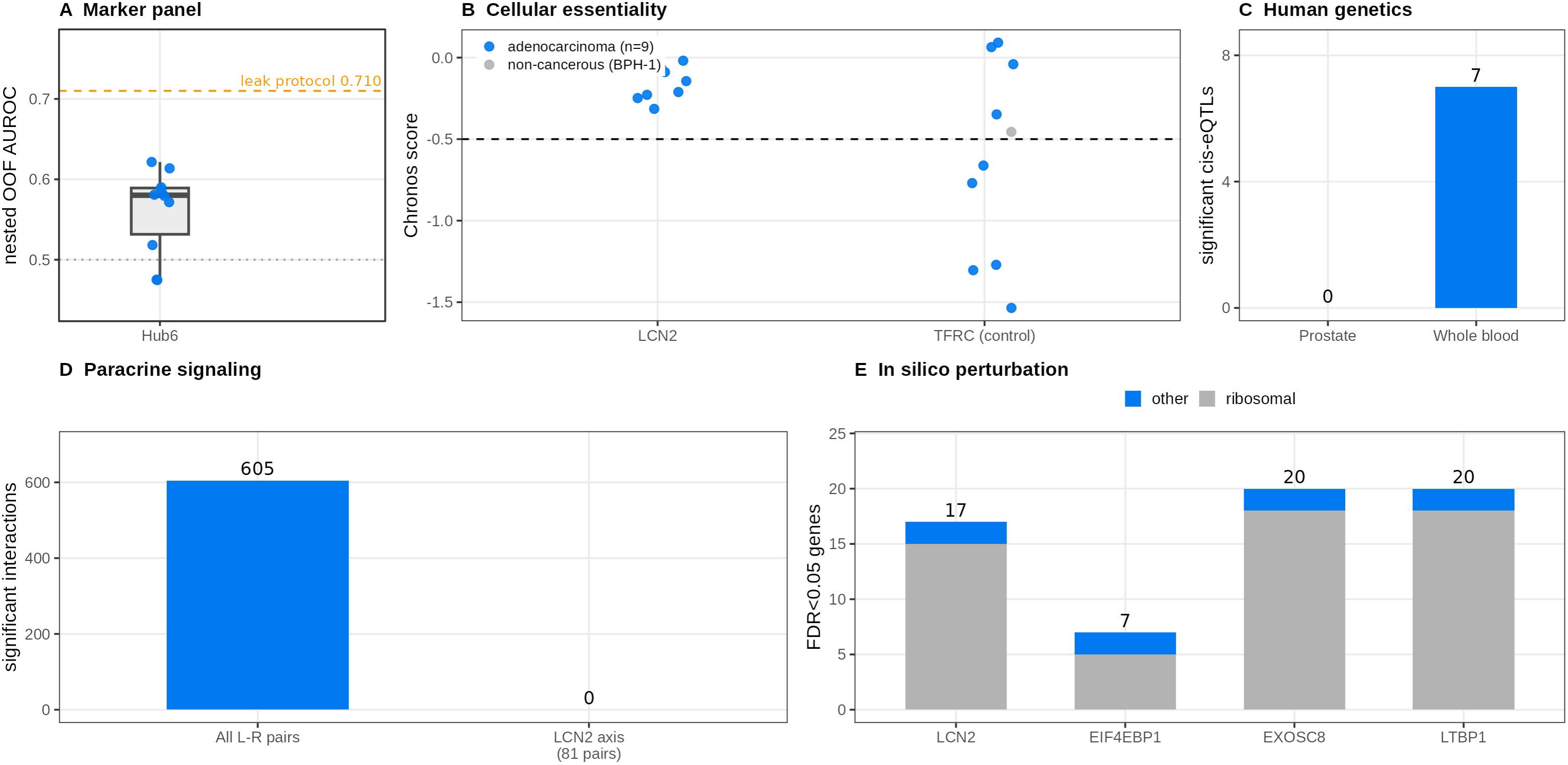
Six conceivable upgrade paths for LCN2, all negative (post-hoc external evidence); five are shown. The sixth path, protein-level Mendelian randomization (UKB-PPP cis-pQTL → PRACTICAL GWAS; Wald OR 1.12, 95% CI 0.18–6.8, p=0.91), is reported in the main text. **(A)** Marker panel: nested out-of-fold AUROC across 10 seeds (median 0.580, range 0.475–0.622); dashed orange line marks the leaky fixed-Hub6 protocol (0.710), shown as a leak reference only. **(B)** Cellular essentiality (DepMap 24Q2): Chronos scores for LCN2 and the TFRC control in prostate-lineage cell lines (blue = adenocarcinoma, n=9; grey = non-cancerous BPH-1); no LCN2 score reaches the −0.5 dependency threshold (dashed line). **(C)** Human genetics: significant LCN2 cis-eQTLs in GTEx v8 (whole blood 7; prostate 0); Open Targets reports no genetic association with prostate cancer (score 0.091, text-mining only). **(D)** Paracrine signaling: CellChat on GSE141445 recovered 605 significant ligand–receptor interactions overall but zero for the LCN2–SLC22A17/LRP2 axis across all 81 compartment pairs (p=1.0; both pairs added manually to the database). **(E)** In silico perturbation: scTenifoldKnk FDR<0.05 hit counts for LCN2 (17; 15 ribosomal) versus three random-gene nulls (7/20/20), all ribosome-dominated.

As a named, tiered hypothesis rather than an upgrade, we note that the club-like→myeloid LCN2 axis has a direct biochemical precedent: the LCN2–FCGR2A ligand–receptor pair derives from a systematic in-vitro IgSF binding screen^18^. Expression-level analyses in an independent cohort (GSE185344) and in spatial data (GSE278936) show concordant LCN2–FCGR2A co-localization, but the axis remains an expression-supported hypothesis whose functional sign is undetermined.

## Discussion

This study localizes a frozen ferro-aging signature in prostate adenocarcinoma, quantifies its prognostic contribution, and resolves its gene-level candidacy. Three principal findings emerge. First, GS-FA is enriched in club-like epithelium with donors as the unit of inference (paired p=0.0039 across 11/11 concordant donors). An independent scorer reproduces the enrichment (UCell p=0.0087), and two independent cohorts replicate it (random-effects pooled Hedges g=1.11, 39 donors, p=0.006; Figure S4). A ferroptosis-regulator set does not reproduce the enrichment (p=0.230), while a senescence set does (p=0.0039). Ferro-aging thus behaves as a composite, senescence-overlapping state rather than a pure ferroptosis program (Figures 2–3; Tables 1–2). Second, on a common analysis set, bulk EN-Cox ablation shows a clear FRG-relative gain (Δ=+0.077) with FA comparable to SEN (Δ=+0.013). An independent engine on identical folds confirms this ordering (Figure 5A; Table 3). The senescence comparator nearly matched FA’s increment over clinical covariates (ΔC=+0.137 vs +0.141). Yet FA added a small, significant unique component beyond clinical+SEN (ΔC=+0.018, likelihood-ratio p=4.0e-4). Ferro-aging is therefore senescence-overlapping but not senescence-redundant. Out-of-fold evaluation preserves the ordering: the FA increment beyond clinical+SEN was at least as large (ΔC=+0.029, bootstrap 95% CI 0.001–0.060). The reverse SEN increment was not distinguishable from zero (ΔC=+0.011, 95% CI −0.003–0.041). Locked external transfer reproduces FA directionality in two cohorts, although the FA–SEN ordering itself is cohort-dependent (Figure 5E; Tables 4–5). Third, both prespecified intersect genes replicate at the gene level in both replication cohorts (LCN2 g=2.68 and 1.32; SETD7 g=−1.22 and −0.71). All four donor-level pseudobulk tests reach p≤0.002, with directions concordant with discovery. LCN2 is thereby a three-cohort club-marker candidate and the study’s prioritized gene-level hypothesis.

Decomposing the signature clarifies what the club enrichment means biologically. The answer is not ferroptosis execution. Only 8 of the 95 GS-FA genes overlap the locked ferroptosis-regulator comparator (GS-FRG). None of the eight is significantly up-regulated in club cells. TFRC, SAT1 and LPCAT3 are unchanged, whereas DPP4 and SLC1A5 are significantly club-low. HMOX1 shows a non-significant upward trend at FDR=0.087, and ALOX15 and NOX4 fall below the pseudobulk expression filter. Iron-handling and ferroptosis-effector genes outside the signature are likewise club-low (GPX4, SLC7A11, ACSL3, NCOA4, FTL and GCLC; FDR 0.002–0.041). In contrast, the strongly club-enriched transcripts include the secreted iron-sequestering proteins CP, LTF and LCN2 (log2FC 3.4–5.9). The club ferro-aging fingerprint therefore reads as an iron-sequestration and senescence-associated secretory state, not the iron-overload–driven lipid-peroxidation program described in primate aging^2^. The signature travels across tissues; the name-level mechanism does not. This decomposition is a direction-of-expression analysis; transcriptomics cannot measure iron load or lipid peroxidation directly.

The gene-level arc resolves asymmetrically. LCN2 stands as a candidate for experimental validation, with its boundaries mapped. Under leak-free nested evaluation, the six-gene hub panel is unstable: 34 genes are ever selected, none universal. The out-of-fold AUROC median is 0.580, with the apparent 0.712 recovered only under a leaky selection protocol. scTenifoldKnk in silico knockout of LCN2 is indistinguishable from random-gene null knockouts (Figure 4). Post-hoc external evidence is uniformly negative across six conceivable upgrade paths (Figure 6): marker panel, cellular essentiality (DepMap), human genetics (GTEx; Open Targets), protein-level Mendelian randomization (UKB-PPP→PRACTICAL), paracrine signaling (CellChat) and in silico perturbation. The exportable unit of this study is therefore the signature, not any single gene. LCN2’s candidacy is correspondingly precise: an expression-level, three-cohort club marker awaiting experimental test.

Beyond LCN2, the club-like state itself nominates dependencies. In DepMap 24Q2, carcinoma lines scoring high on a club-derived 50-gene signature show enriched dependency on a basal-epithelial survival axis (Spearman r up to −0.51 for KLF5 and −0.42 for EGFR, concordant in pan-cancer and carcinoma-only frames). KLF5 is itself club-high at the donor level in the present single-cell data (paired Wilcoxon p=0.005, 10/13 donors concordant), making it the one candidate with both dependency-level and in-situ expression support; EGFR, ERBB2 and the integrins show no in-situ overexpression, consistent with dependency without overexpression. We nominate KLF5 as a testable state-dependency of the club-like epithelial state.

Two aspects of this study generalize beyond this dataset. The first is the unit of inference. Cell-level tests on scRNA-seq data pseudoreplicate cells from the same donor and can produce spuriously small p-values. The ferro-aging template has already produced cell-level-significant, donor-level-null results in benign prostatic hyperplasia⁵. A reassessment of microglial ferro-aging in Alzheimer’s disease reached the same donor-level-null conclusion across four cohorts^6^. Our core localization claim survives exactly the test those studies fail. The support is paired donor-level testing with full concordance across 11 donors, an independent scoring method, and donor-level replication in two further cohorts with no detectable between-cohort heterogeneity. We regard it as the strongest evidence this study offers. The second is evaluation hygiene for small gene panels. Selection performed once on full data inflated the Hub6 AUROC from 0.580 to 0.712. Any fixed-panel classifier in this literature should be presumed to suffer such a gap until nested evaluation shows otherwise.

Relative to the ferro-aging computational arcs developed in kidney disease^3^ and renal cell carcinoma^4^, the present prostate spine is deliberately disease-specific. We borrow the workflow, not the mechanism claims: SOCS2, for example, is significant only in our sensitivity arm. The practical value is prioritization. Club-like epithelium offers a cellular read-out for ferro-aging scores in the prostate, and LCN2 a testable candidate.

Three lines of evidence position the ferro-aging club-like state as a benign, resident epithelial program retained within tumor tissue rather than a tumor-expanded or tumor-promoting compartment. First, expression-inferred copy-number profiling (GSE141445; chromosome-arm resolution, immune/endothelial cells as diploid reference) shows club-like cells are CNA-quiet: arm-level deviation indistinguishable from the diploid reference (donor-level paired Wilcoxon p=0.32, n=11) and significantly below tumor epithelium (p=0.00098), which carries the expected 8p-loss / 8q-gain / 13q-loss pattern. Second, in paired tumor–benign single-cell samples (GSE185344, 7 pairs), the FA signature is not tumor-enriched (p=0.30); the club-50 signature trends toward the benign side (6/7 pairs, p=0.078). Third, across a 52-section Visium disease spectrum, section-level FA scores are flat from BPH through CRPC and lower in metastases (p=0.00067), and within sections the state colocalizes with hypoxic, interferon-rich niches in benign and tumor tissue alike (median Spearman r≈+0.3). A diploid, niche-associated, benign-like compartment is thus retained rather than expanded in prostate tumors. This identity constrains translation concretely: ablation would hit normal-like epithelium, whereas the state’s retention in tumors makes it a rational substrate for biomarker use, surface-antigen nomination and secreted-axis interrogation.

The state also carries a distinctive surfaceome: 147 club-high surface proteins, enriched 2.8-fold over background (Fisher p=2e-21). Detection-stability ranking prioritises PIGR, GPRC5A, PDZK1IP1, MUC1 and CX3CL1 (club detection 25–51% across 9–11 of 11 donors); antigens with ADC precedent (CEACAM5, MSLN, SLC34A2, VTCN1) are sparse subpopulation events (≤8% club detection), and no canonical luminal prostate surface antigen (FOLH1, STEAP1/2, PSCA) is club-high. A state-specific surface address is therefore nominable, and antibody-level validation is the natural next step.

Several limitations qualify these conclusions. The single-cell evidence base is modest: three cohorts meta-analyzed, 39 eligible donors, and 2,255 club cells across two platforms (10x Chromium and Seq-Well S3). One discovery patient contributed a lymph-node metastasis, and spatial transcriptomics is lacking. The bulk analyses rely on public cohorts with heterogeneous endpoints (PFI vs BCR). BCR events are sparse on GSE70768 (19/112), and FA discrimination is modest on GSE116918 (C=0.592). External cohorts required microarray probe mapping (GPL10558/GPL25318) with incomplete signature coverage. Calibration and decision-curve analysis of the FA risk score are post hoc, restricted to out-of-fold predictions at a single 36-month horizon with 89 events (Supplementary Figure S3). The study is computational throughout. Within those bounds, the study delivers a prespecified computational spine: donor-level localization, common-n ablation, locked external transfer, and an explicitly downgraded gene-level hypothesis.

### Funding

This work was supported by the Natural Science Foundation of Jiangsu Province (BK20231189), the PanFeng Innovative Team Project of The Third Affiliated Hospital of Soochow University (KY20252469), the Changzhou Applied Basic Research Project (CJ20252032), and the Undergraduate Training Program for Innovation and Entrepreneurship, Soochow University (X2025102850485).

## Methods

### Gene sets

GS-FA (n=95) was frozen from the open ferro-aging table^4^ (provenance and SHA recorded in the analysis repository; Table 1). Comparators: ferroptosis regulators (WikiPathways ferroptosis; GS-FRG), SenMayo senescence^19^ (GS-SEN), and Hallmark androgen response (GS-AR).

### Single-cell scoring and donor-level localization (GSE141445)

Processed GSE141445 counts^8^ (13 patients; 25,574 epithelial cells; 296 club-like under the prespecified annotation contract) were scored per cell for each gene set. The primary scorer was verified against UCell as an independent method (Spearman ρ=0.887 between donor medians). Primary inference is at the donor level. Per-donor median scores in club-like versus other epithelial cells were compared by paired two-sided Wilcoxon signed-rank tests in the 11 eligible donors (≥5 club and ≥5 other epithelial cells). Exact p-values are reported alongside asymptotic ones. A linear mixed model (score ∼ club + (1|patient)) on all eligible cells served as a cell-level sensitivity that models within-donor correlation. The predeclared AR-low arm compared per-donor median FA between AR-low and AR-high cells (n=13 donors). A separate comparison tested club versus other epithelium within AR-low cells (primary: all eligible cells; sensitivity: ≥5-cell floor, n=10). Cell-level unadjusted statistics are descriptive only and are never used as test evidence.

### Replication cohorts and meta-analysis

Two independent cohorts carrying native club labels were analyzed under the locked protocol. GSE176031^9^ (Seq-Well S3) contributed tumor-arm samples (biopsies and radical-prostatectomy tumor regions; paired-normal and organoid samples excluded) from 11 donors. Club cells were taken from the authors’ epithelial annotation (872 club cells cohort-wide). GSE181294^10^ (10x Chromium) contributed 18 tumor samples with a native Epithelial_Club label (2,827 club cells cohort-wide). Raw counts were re-scored for GS-FA with the identical scoring pipeline (library-size normalization to 10,000, log1p, scanpy score_genes with default controls applied to all tumor-arm cells of each cohort; 94/95 and 93/95 GS-FA genes covered, respectively). Donor-level testing applied the discovery eligibility floor (at least 5 club and at least 5 other epithelial cells per donor) with paired Wilcoxon signed-rank tests. As in the discovery cohort, other epithelium pools all remaining epithelial labels including tumor-labelled cells. Per-cohort effects are Hedges g of the donor-level club−other median difference (standardized mean change with small-sample correction; sampling variance 1/n + dz^2/(2(n−1)), correction applied). Cohort effects were combined with a DerSimonian–Laird random-effects model, Hartung–Knapp–Sidik–Jonkman confidence intervals and leave-one-out analysis (metafor 5.2.1). A scoring-pool sensitivity for GSE176031 (scoring restricted to epithelial cells rather than all tumor-arm cells) was concordant (p=0.027; g=1.14). For the two predeclared intersect genes (LCN2 and SETD7), gene-level replication used donor-level pseudobulk expression. Raw counts were summed within donor and arm, CPM-normalized, and paired log2(CPM+1) differences were tested with the same paired Wilcoxon signed-rank tests and eligibility floor. The two predeclared genes set a Bonferroni threshold of α=0.0125.

### Donor-level pseudobulk differential expression

Raw epithelial counts were aggregated per donor × arm (club-like vs other) and tested with edgeR quasi-likelihood GLMs with design ∼patient+arm. The primary arm required ≥10 cells per donor-arm (7 donors); a sensitivity arm used ≥5 cells (11 donors). The discovery layer is the intersection of FDR<0.05 genes with GS-FA (19 and 29 genes respectively; 18 shared).

### Bulk ablation (TCGA-PRAD)

Gene expression and clinical fields were obtained via cBioPortal extracts^20^. Primary models: elastic-net Cox (glmnet, α=0.5; penalization grid locked) on FA/FRG/SEN genes for PFI, evaluated by five-fold cross-validated C-index. All ablation contrasts use the common complete-case analysis set across the three sets (n=460; 90 events) to avoid sample-size confounding. A lifelines (Python) bridge refit on identical folds serves as an engine robustness check. Secondary analyses: Kaplan–Meier median split of FA risk (log-rank), time-dependent AUROC at 12/36/60 months, and multivariable Cox with age and pathologic T (incremental C-index). Post-hoc model validation used the five-fold out-of-fold linear predictors of the FA model. Predicted 36-month PFI risks were grouped into quintiles and compared with Kaplan–Meier-observed event rates (calibration). Decision-curve analysis (dcurves 0.5.1^11^) compared the net benefit of clinical covariates plus out-of-fold FA risk against clinical covariates alone across threshold probabilities. Head-to-head increments were additionally evaluated out-of-fold. Each signature’s five-fold out-of-fold linear predictor was held fixed as a covariate, and only the combining Cox coefficients were refit on the clinical complete-case subset (n=453). In addition, 2,000 patient-level bootstrap replicates yielded percentile intervals for the unique increments (concordance computed with the same Harrell C implementation used throughout).

### Hub nomination under nested cross-validation

Gene selection (the predeclared LASSO/SVM-RFE/random-forest intersect) was evaluated by nested cross-validation: 10 seeds × 5 outer folds, with the entire selection pipeline re-run inside each outer training fold. Out-of-fold predictions were scored by AUROC. Selection stability is reported as per-gene selection counts across the 50 folds. A conditional fixed-Hub6 evaluation (selection on full data, then cross-validation) was also performed to quantify the leak.

### External validation (locked)

GSE70768^21^: TCGA-fitted elastic-net Cox coefficients (and the fixed Hub6 logistic) were applied without retraining after GPL10558 probe→symbol mapping. Discrimination on BCR case–control labels was scored by AUROC. GSE116918^22^: GPL25318 series matrix with probe→symbol mapping; locked risk scored by C-index on BCR survival. No model component was refit on external data.

For adjusted external analyses, GSE116918 probes were mapped to gene symbols with the ADXPC platform annotation (GPL25318_ADXPCv1a520642; probes collapsed to genes by maximum variance; 91/95 GS-FA genes covered). The locked TCGA elastic-net Cox coefficients were applied without retraining, and the resulting risk score was tested in univariable and multivariable Cox models of biochemical recurrence adjusting for Gleason grade, T stage and age, with C-index increments against the clinical-only model. An unweighted summary of the same genes (mean of per-gene z-scores across samples, itself standardized; HR per SD) was contrasted with the locked weighted score in both cohorts. For TCGA-PRAD, Gleason scores were retrieved from the GDC API (diagnoses.gleason_score; one value per patient), and multivariable models adjusted for Gleason score, pathologic T, pathologic N and age on the PFS endpoint.

### scTenifoldKnk with null controls

scTenifoldKnk^23^ was run on the epithelial count matrix (1,693 genes) with true gKO=LCN2 and three random-gene null knockouts (EIF4EBP1, EXOSC8, LTBP1). FDR<0.05 hit counts and ribosomal content were compared directly.

### Post-hoc external evidence (LCN2 upgrade paths)

DepMap 24Q2 Public^12^ (CRISPRGeneEffect Chronos scores; Model.csv annotations): LCN2 and TFRC gene effects were extracted for prostate-lineage models, with −0.5 as the dependency threshold. GTEx v8^13^ significant cis-eQTLs for LCN2 (ENSG00000148346.11) were counted per tissue via the GTEx Portal. Open Targets Platform^14^ association scores for LCN2–prostate carcinoma were decomposed by data source. CellChat 2.2.0.9001^17^ was run on the full GSE141445 object (36,424 cells; nine compartments) with the default human CellChatDB (2,057 ligand–receptor pairs). Because LCN2–SLC22A17 and LCN2–LRP2 are absent from the default database, both pairs were added manually (2,059 pairs) and inference was re-run. Communication probabilities for the LCN2 axis were read across all 81 source→target compartment pairs.

### Protein-level Mendelian randomization

Genetic instruments for circulating LCN2 were taken from the UK Biobank Pharma Proteomics Project European-ancestry pQTL summary statistics (Olink Explore)^15^. The lead cis-pQTL for LCN2 (9:128147523_C_T, rs141133129; GRCh38) reached β=−0.0496 per normalized LCN2 unit (SE 0.0055, p=1.1e-19, n=32,530; F-statistic 82.5, well above the conventional weak-instrument threshold of 10). Outcome summary statistics were the PRACTICAL prostate-cancer GWAS (GCST006085, harmonised to GRCh38; 79,148 cases and 61,106 controls per the catalog record)^16^. Variants were matched by harmonised position, outcome effects were harmonized to the LCN2-raising allele, and the causal estimate was the Wald ratio β_outcome/|β_exposure| with a first-order standard error and two-sided normal p-value. The LCN2 locus was scanned for prostate-cancer signal in a ±500-kb window (GRCh38 chr9:127.6–128.7 Mb). A second independent cis lead (9:128143270_TCA_T; SCALLOP/UK Biobank pQTL meta-analysis, GCST90860475) was absent from the PRACTICAL genotyping and imputation panel (no position match within ±10 bp with allele matching), so the analysis remained single-instrument and pleiotropy-robust estimators were not applicable.

### LCN2–FCGR2A co-localization

LCN2–FCGR2A co-localization was assessed in an independent single-cell cohort (GSE185344; 57,697 cells, authors’ annotations) as ligand–receptor detection and epithelial→macrophage axis strength under a cell-permutation null (B=1,000), and in GSE278936 Visium sections as myeloid-neighborhood enrichment around LCN2-positive spots, including an epithelium-conditioned control (LCN2+ versus LCN2− epithelial spots) to exclude epithelial-proximity confounding; section-level directionality was summarized across sections.

### Club-state dependency scan (DepMap 24Q2)

The club-50 signature (top 50 club-high DEGs by logFC at FDR<0.05) and GS-FA were scored per DepMap 24Q2 cell line as the mean of per-gene z-scores of OmicsExpression. Genome-wide CRISPR Chronos gene effects (CRISPRGeneEffect) were rank-transformed per line, and Spearman correlations between signature score and each gene’s dependency rank were computed across pan-cancer (n=1,066), carcinoma (n=445; Oncotree carcinoma/adenocarcinoma diagnoses) and prostate-adenocarcinoma frames; a negative correlation indicates greater dependency in high-scoring lines.

### In-situ expression of nominated axes

Nominated genes were quantified in a single streaming pass over the GSE141445 raw count matrix: per-gene detection fraction and mean log1p(CP10k) in club-like versus other epithelial cells. Donor-level mean expression was compared by paired two-sided Wilcoxon signed-rank tests with the donor as the unit of inference, consistent with the primary single-cell analyses.

### Club-state surfaceome nomination

Club-high DEGs (FDR<0.05 and logFC>0; 520 genes) were intersected with the UniProt human cell-membrane compartment list (SL-0039; 4,133 proteins), yielding 147 club-state surface proteins; enrichment over all tested genes was assessed by Fisher’s exact test (OR=2.84, p=2.0e-21). Membrane topology (transmembrane, signal-peptide/GPI, peripheral) was taken from UniProt annotations, and prostate specificity from HPA consensus nTPM (prostate versus the maximum of other tissues). Detection stability of each candidate was quantified from the in-situ scan above as club-cell detection fraction, club/other detection ratio, and the number of donors with ≥5% club detection; an equal-weight rank composite across these dimensions defined the robust and sparse layers.

### Expression-inferred copy-number profiling

Genes were assigned to hg38 chromosome arms via mygene (18,967 of 25,044 genes mapped) with a centromere table for p/q assignment. Per-cell, per-arm mean expression (CP10k, no log transform) was computed in a single streaming pass over the GSE141445 raw matrix, and arm values were z-scored per arm against a diploid reference (myeloid, T-cell, B-cell and endothelial compartments). Per-cell CNA magnitude was the median |z| across arms; per-donor compartment medians were compared by paired two-sided Wilcoxon signed-rank tests (n=11 donors).

### Paired tumor–benign single-cell comparison (GSE185344)

GSE185344 paired tumor/benign prostate samples (7 pairs) were scored on epithelial cells (authors’ cluster annotation). Signature scores (GS-FA; club-50) were the mean of per-gene z-scores of log1p(CP10k); per-sample medians were compared between paired tumor and benign samples by paired two-sided Wilcoxon signed-rank tests (n=7 pairs).

### Spatial transcriptomics (GSE278936)

Fifty-two Visium sections spanning BPH (n=4), treatment-naïve (17), neoadjuvant-hormone-treated (22), CRPC (5) and metastasis (4) were scored per spot (mean of per-gene z-scores of log1p(CP10k)). Section-level summaries (median spot score) were compared across disease classes by Kruskal–Wallis tests with pairwise Wilcoxon tests. For niche analyses, per-spot FA scores were correlated (Spearman) within each section with hypoxia (15 genes), interferon (12 genes), SASP (8 genes) and epithelial-content (5 genes) signatures, with strict variants excluding genes shared with GS-FA; section-level correlation coefficients were tested against zero by one-sample Wilcoxon signed-rank tests, keeping the section as the unit of inference.

### PamGene perturbation evidence (GSE225341/GSE226432)

Public PamGene phosphotyrosine-kinase activity profiles of LPS/IFNγ-activated primary murine bone-marrow-derived macrophages treated with recombinant LCN2 versus vehicle (GSE225341; five paired mice) were reanalyzed at the peptide level with paired two-sided exact tests (with n=5 pairs, the minimum achievable p-value is 0.0625). The companion transcriptome (GSE226432; Clariom; M2-polarized BMDM ± LCN2; n=3 per arm; two time courses) was tested genome-wide (18,781 genes).

### Public immunohistochemistry query (Human Protein Atlas)

The Human Protein Atlas v23 pathology and normal-tissue downloadable tables (v23.proteinatlas.org)^24^ were queried for 19 nominated and control markers. For each marker, prostate-cancer patients (≤12 per marker) were counted by staining level (High/Medium/Low/Not detected); the positive fraction was (High+Medium+Low)/total. Normal prostate glandular-cell staining level was taken from the normal-tissue table.

### Statistics and software

Two-sided tests unless stated; donors are the unit of inference for single-cell claims. R (edgeR, glmnet, survival, UCell, scTenifoldKnk, metafor) with a Python lifelines bridge for engine comparison. The frozen seed was 20261126. Script hashes, audit gates and figure–data concordance checks are available in the accompanying repository.

### Data availability

Public accessions: GSE141445, GSE176031, GSE181294, GSE70768 and GSE116918 (GEO); TCGA-PRAD via cBioPortal extracts. Locked gene-set files, primary figures (Figures 1–6 and Supplementary Figures S2–S4), Tables 1–7 and the analysis code accompany this manuscript. Post-hoc external resources: DepMap 24Q2 Public, GTEx Portal (v8) and the Open Targets Platform. Post-registration analyses additionally used GSE185344, GSE278936, GSE225341 and GSE226432 (GEO); UKB-PPP pQTL summary statistics^15^; the PRACTICAL GWAS (GWAS Catalog GCST006085)^16^; and Human Protein Atlas v23 downloadable tables^24^.

## Supporting information

Supplementary Materia

## Data Availability

All data analyzed in this study are publicly available: GSE141445, GSE176031, GSE181294, GSE185344, GSE225341, GSE226432, GSE278936, GSE70768 and GSE116918 (Gene Expression Omnibus); TCGA-PRAD via cBioPortal. External resources: DepMap 24Q2 Public, GTEx Portal v8, Open Targets Platform, UK Biobank Pharma Proteomics Project pQTL summary statistics, PRACTICAL prostate-cancer GWAS (GWAS Catalog GCST006085), and Human Protein Atlas v23. Locked gene-set files, processed scores, Tables 1-7 and analysis code accompany this manuscript; additional processed data are available from the corresponding authors upon reasonable request.

https://www.cbioportal.org/

https://www.ncbi.nlm.nih.gov/geo/query/acc.cgi?acc=GSE141445

https://www.ncbi.nlm.nih.gov/geo/query/acc.cgi?acc=GSE176031

https://www.ncbi.nlm.nih.gov/geo/query/acc.cgi?acc=GSE181294

https://www.ncbi.nlm.nih.gov/geo/query/acc.cgi?acc=GSE70768

https://www.ncbi.nlm.nih.gov/geo/query/acc.cgi?acc=GSE116918

https://www.ncbi.nlm.nih.gov/geo/query/acc.cgi?acc=GSE185344

https://www.ncbi.nlm.nih.gov/geo/query/acc.cgi?acc=GSE225341

https://www.ncbi.nlm.nih.gov/geo/query/acc.cgi?acc=GSE226432

https://www.ncbi.nlm.nih.gov/geo/query/acc.cgi?acc=GSE278936

---

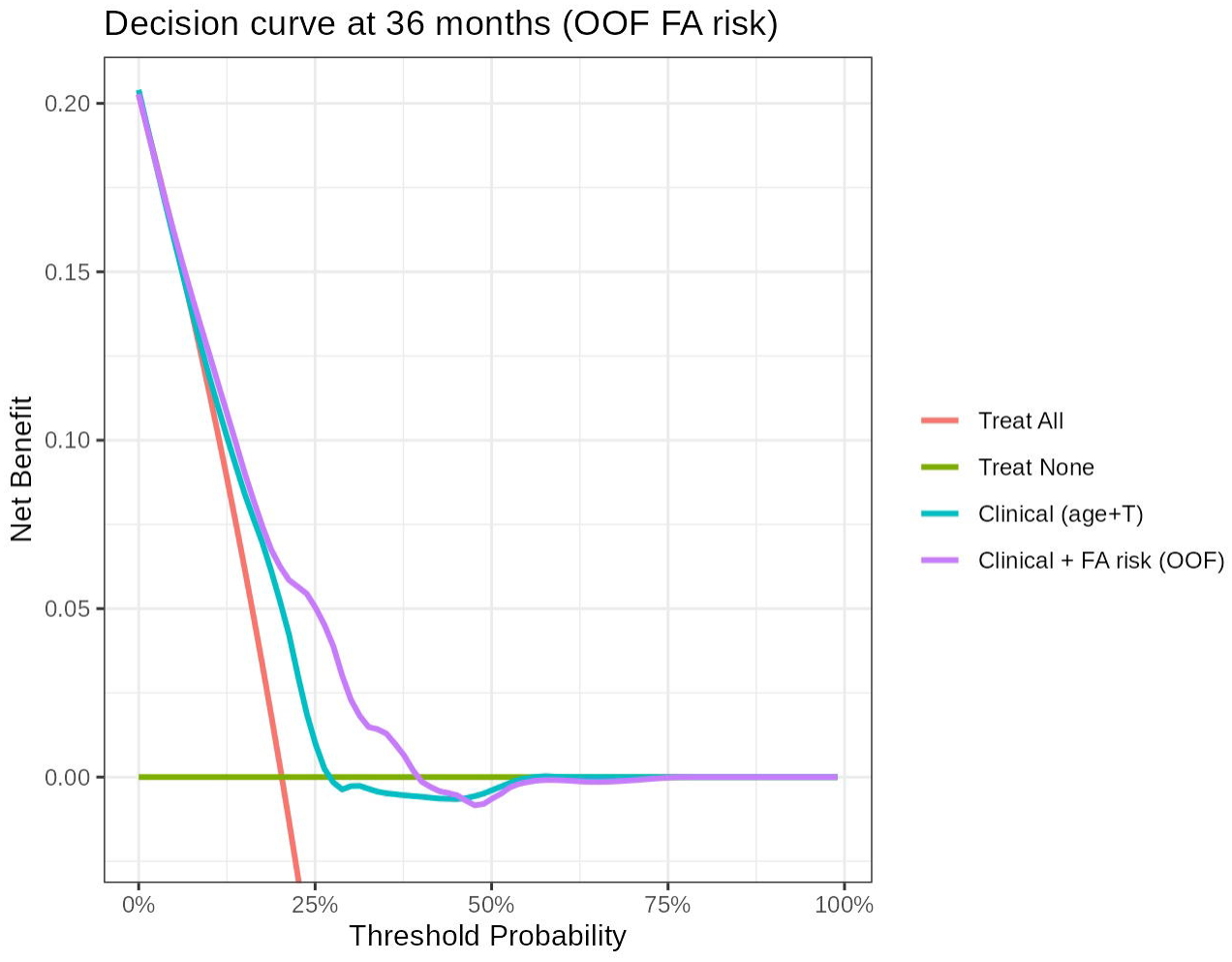

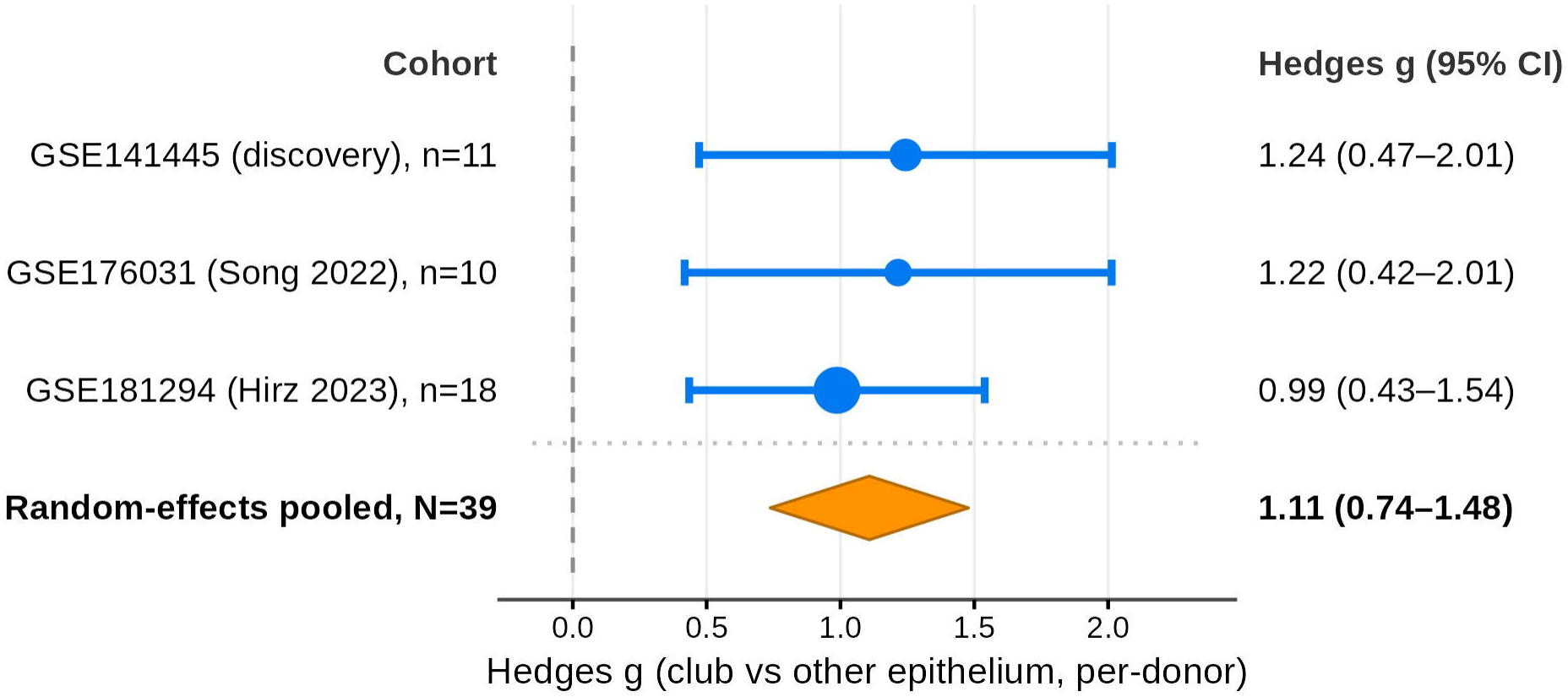

**Supplementary Figure S2.**
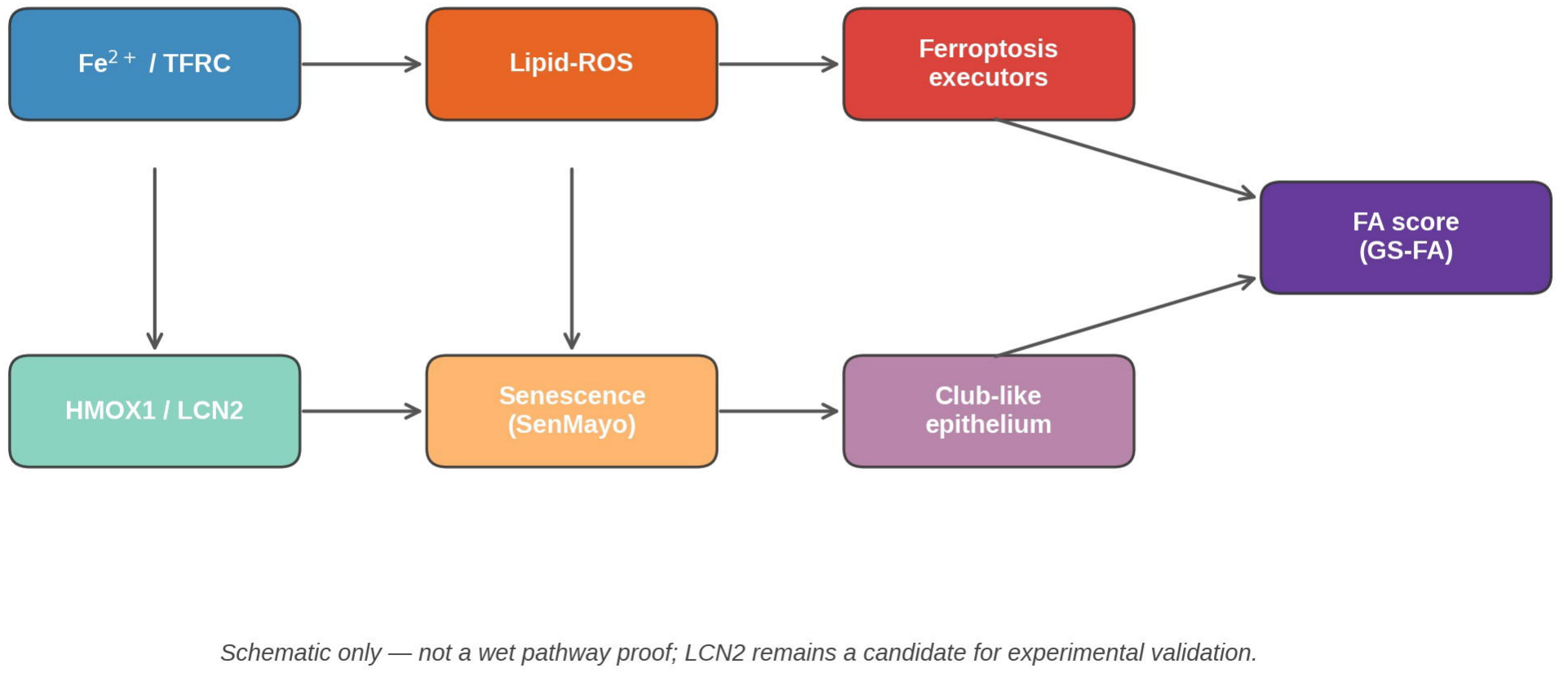
Ferroptosis-aging schematic (non-quantitative)

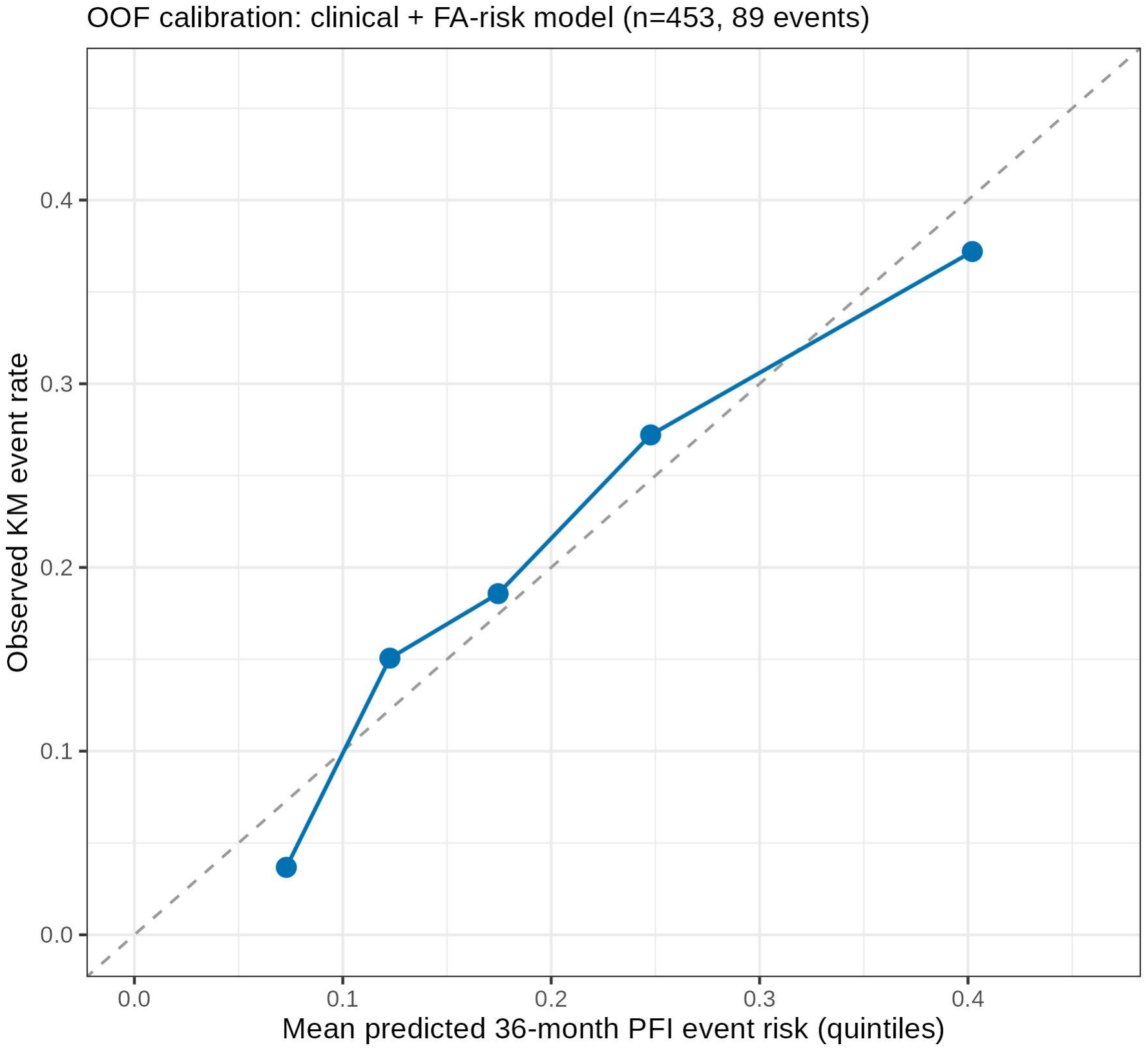

