## Supplementary Materia for "Club-like epithelial enrichment of a ferro-aging gene signature in prostate adenocarcinoma, with FRG-relative prognostic gain comparable to senescence"

### Supplementary Results

#### Orthogonal perturbation evidence for LCN2–myeloid signaling

In an independent public perturbation dataset (GSE225341²⁵; PamGene phosphotyrosine kinase profiling of murine M2 bone-marrow-derived macrophages treated with recombinant LCN2), the SYK activation-loop peptide (KSYK_518_530) was elevated in 5/5 treated mice (median log2FC 0.53; p=0.0625, the discrete floor of the n=5 permutation test) and PLCG2 peptides in 5/5 (log2FC 1.62), consistent with Fc-receptor-proximal SYK/PLCγ2 pathway engagement. Three caveats bound this observation: the sample size fixes the achievable p-value at 0.0625; mouse lacks an FCGR2A ortholog, so any FcγR engagement bypasses the nominated human receptor; and the literature on LCN2’s macrophage polarity effect is sign-conflicted (pro-inflammatory M1²⁶,²⁷ versus anti-inflammatory²⁸–³⁰). The downstream transcriptional response in the companion dataset (GSE226432) was null across 18,781 genes. We therefore report SYK/PLCγ2 engagement as a weak, direction-agnostic functional clue, not as mechanistic confirmation.

#### Public immunohistochemistry corroboration (Human Protein Atlas v23)

As an orthogonal protein-level check, we queried the Human Protein Atlas (v23)²⁴ pathology and normal-tissue immunohistochemistry tables for the nominated markers. Three observations corroborate the single-cell findings. First, the iron-storage machinery and the nominated state transcription factor are present at protein level in nearly all prostate cancers scored (FTH1 12/12, FTL 11/12, KLF5 11/12 patients positive), confirming that the iron-retentive program is protein-detectable in tumor tissue. Second, robust-layer surface nominees are protein-detectable in the majority of cancers (CX3CL1 12/12, PDZK1IP1 10/12, MUC4 8/12, PIGR 7/12), whereas all four sparse-layer nominees (CEACAM5, MSLN, NCAM1, SLC34A2) were not detected in any of the 9–12 scored cancers — the expected pattern for markers of a rare (2–8% detection frequency) subpopulation surveyed by TMA-scale sampling, rather than evidence of absence. Third, the club-defining secretoglobin SCGB1A1 was not detected in any cancer core (0/8) and is therefore not a viable IHC readout for this state in prostate; PIGR or KLF5 are the practical IHC candidates. Normal prostate glandular cells were negative-to-low for PIGR, so PIGR protein appears cancer-associated; the single-cell benign enrichment reflects the club compartment specifically, and the two observations are compatible at different spatial resolutions.

### Supplementary Figure Captions

**Supplementary Figure S2 | Ferroptosis–aging schematic.**
Non-quantitative pathway cartoon linking iron/TFRC, lipid-ROS, HMOX1/LCN2, senescence and club-like epithelium into the FA score; the schematic is illustrative and is not evidence of pathway activity.

**Supplementary Figure S3 | Out-of-fold validation of the FA risk model at 36 months.**
**(A)** Calibration: quintiles of out-of-fold predicted 36-month PFI risk versus Kaplan–Meier-observed event rates (n=453; 89 events; predicted/observed 0.073/0.037, 0.123/0.151, 0.175/0.186, 0.248/0.272, 0.402/0.372). **(B)** Decision-curve analysis: net benefit of clinical covariates plus out-of-fold FA risk versus clinical covariates alone; the FA-containing model shows higher net benefit across roughly 15–50% threshold probabilities.

**Supplementary Figure S4 | Cross-cohort replication and meta-analysis of club-epithelial GS-FA enrichment.**
Forest plot of per-cohort Hedges g (standardized donor-level club versus other epithelium median difference): GSE141445 (discovery, n=11), GSE176031 (Song 2022, native club annotation, n=10) and GSE181294 (Hirz 2023, native Epithelial_Club, n=18); point size is proportional to inverse-variance weight. Orange diamond: DerSimonian–Laird random-effects pooled estimate with Hartung–Knapp–Sidik–Jonkman 95% CI (g=1.11, 0.74–1.48, p=0.006; I2=0%; N=39 donors). All leave-one-out pooled estimates remain positive (1.06/1.07/1.23). Eligibility floor, scorer and test identical to the discovery arm; club labels in the replication cohorts are the authors’ native annotations, independent of GS-FA.
